# Optical pulse morphology across the adult lifespan at the head and fingertip

**DOI:** 10.64898/2026.12.26.26371519

**Authors:** Anirban Dutta

## Abstract

Optical pulse signals reflect vascular dynamics and light propagation through tissue. We tested whether pulse morphology carries information about chronological age beyond light level and signal quality. We analysed time-domain functional near-infrared spectroscopy in 454 adults aged 18–87 years across two partially overlapping headset cohorts and four-wavelength fingertip photoplethysmography in 252 adults aged 21–90 years. The ratio of the third harmonic to the fundamental was smaller at older ages in both headset cohorts (partial ρ = −0.57 and −0.35) and at the fingertip (−0.61). The estimated ratio was 6.5–9.9% lower per decade of age. At the head, associations were similar after correction for local background power (−0.55 and −0.35) and persisted after adjustment for light level, photon time of flight and noise (−0.49 and −0.24). At the fingertip, the association after adjustment for light level and signal quality was −0.50. Adding harmonics to optical covariates reduced mean absolute error in age prediction by 0.55 years across headset cohorts (95% confidence interval 0.20 to 0.90). The reduction was 0.80 years in the primary cohort and 0.24 years in the replication cohort. At the fingertip, third-harmonic ratios reduced error by 2.41 years (1.20 to 3.51) beyond light level and signal quality. Pulse morphology was associated with chronological age across sites. Its specificity for vascular ageing requires independent validation.

## 1 Introduction

Large-artery stiffening reduces the ability of the aorta and carotid arteries to buffer pulsatile flow. Greater transmission of pulsatility into the cerebral circulation has been associated with white-matter damage, silent infarcts and poorer cognition [1–3]. Arterial stiffness and pressure pulsatility are associated with mild cognitive impairment and dementia. Among people with mild cognitive impairment, higher pulse wave velocity predicts progression to dementia [4,5]. Phase-contrast magnetic resonance imaging also shows less attenuation of pulsatile flow along the cerebral arteries in older adults [6]. These observations implicate altered pulsatility alongside endothelial dysfunction, impaired autoregulation and neurovascular uncoupling in vascular contributions to cognitive decline [7–9]. A central measurement problem is whether non-invasive optical recordings can distinguish age differences in pulsatility from differences in tissue optics.

Diffuse optical measurements of the head have linked pulse amplitude, transit time and estimates of arterial elasticity to age and cognition [10]. Pulse morphology and timing measured by photoplethysmography (PPG) also carry information about vascular age and aortic stiffness [11,12]. In continuous-wave functional near-infrared spectroscopy (fNIRS), scalp and systemic signals can dominate the measured haemodynamic response [13–17]. Time-domain fNIRS provides complementary measures of the photon time-of-flight distribution. Its integral, mean and variance differ in their sensitivity to deeper tissue [18,19]. Whole-head time-domain systems [20,21] and an open dataset spanning adulthood [22] allow these differences to be studied across a broad age range.

Age is also associated with slower haemodynamic rhythms. Spontaneous low-frequency oscillations in cerebral haemodynamics [23] are smaller in older adults [24], and age and cognitive load influence very-low-frequency (VLF) oscillations in cerebral haemodynamics and blood pressure [25]. Whether age differences in slow head signals remain after accounting for pulse rate and pulse amplitude is uncertain.

Output-only methods estimate oscillatory properties from recorded responses when the driving inputs are unknown [26–29]. Previous fNIRS studies have characterised haemodynamics in older adults with type 2 diabetes [30] and proposed modal analysis for monitoring cerebrovascular responses to neurostimulation [31]. During a repeated Mini-Cog sequence, dynamic mode decomposition (DMD) of prefrontal total haemoglobin showed a within-session increase in mean modal frequency associated with a redistribution of shared VLF power [32].

We tested whether pulse morphology at the head varied with age after adjustment for light level, photon time of flight and noise, and whether it improved age prediction beyond light level. We assessed its repeatability across sessions and tasks and its recovery at the headset sampling rate. In an independent fingertip sample, we examined whether pulse shape showed a similar age association and whether the distribution of pulsatility across wavelengths added information beyond pulse morphology and damping. We then tested whether older adults showed a larger shared component in slow head signals and whether it remained after removal of pulse rate and pulse amplitude. Secondary analyses of pulse amplitude across separations, modal frequencies, head cardiac damping and coupling between slow rhythms and pulse amplitude are reported in Online Resource 2.

## 2 Methods

### 2.1 Datasets and cohorts

The Kernel Cognitive Aging dataset (OpenNeuro ds009191, version 1.0.1) [22] includes whole-head time-domain fNIRS recordings acquired with Kernel Flow2 headsets [20,21] from 480 adults aged 18–87 years. The three headset generations were Flow2.1, Flow2.2 and Flow2.3. Each channel provided the integral (M0), mean (M1) and variance (M2) of the photon time-of-flight distribution at 690 and 905 nm. The nominal sampling rates were 4.76 Hz for the moments and 9.5 Hz for the optically derived pulse signal.

The rest protocol comprised 30 s of rest followed by the Inscape movie for approximately 186 s in sessions 1 and 2 or 405–418 s in sessions 5 and 6. Movie viewing was the fifth task in sessions 1 and 2. In sessions 5 and 6, 403 of 409 recordings followed a 30-min cognitive battery. The Trail Making Test (TMT) comprised a tracing control block, TMT-A and TMT-B with 10-s rests between blocks. Block durations provided completion times. In sessions 3 and 4, the paired-associate task began with 10 s of rest followed by two cycles of encoding (54 s), distraction (15 s) and free recall (27–33 s).

Paired-associate encoding was the first recording after headset placement. We used it to examine the third harmonic during a second task and for the modal comparison in Online Resource 2. The TMT assessed visuospatial and executive performance. We used it for analyses of task performance and cross-task prediction (Online Resource 2).

For the primary cohort, we selected one Flow2.2 movie recording per participant from sessions 5 and 6, preferring session 5 (n = 264, ages 18–87 years). For the replication cohort, we selected one Flow2.1 recording from sessions 1 and 2, preferring session 1 (n = 203, ages 31–81 years). Thirteen participants contributed to both cohorts, yielding 454 unique individuals. Both single-recording cohorts excluded recordings sampled at 3.76 Hz.

The pooled VLF analysis included 409 recordings with at least 360 s of movie viewing from 302 participants across all headset generations in sessions 5 and 6. The TMT analysis included 346 Flow2.1 recordings from 204 participants. All 53 participants in the encoding analysis belonged to the replication cohort and were aged 32–75 years. Of their 106 Flow2.1 recordings, all contributed to the cardiac profile analysis and 103 met the 240-s duration criterion for VLF analysis.

The independent Hb-PPG dataset [33] comprised reflectance PPG recordings from the left index finger of 252 adults aged 21–90 years. Recordings lasted up to 60 s at 200 Hz and used wavelengths of 660, 730, 850 and 940 nm. Brachial systolic and diastolic blood pressure were available for 241 participants. Table 1 summarises the cohorts.

**Table 1.** Cohort characteristics

|  | **Head, primary** | **Head, replication** | **Head, 7-min VLF set** | **Head, TMT** | **Fingertip** |
|---|---|---|---|---|---|
| Dataset / device | Kernel ds009191, Flow2.2 | Kernel ds009191, Flow2.1 | Kernel ds009191, Flow2.1/2.2/2.3 | Kernel ds009191, Flow2.1 | Hb-PPG, 4-wavelength PPG |
| Sessions | 5 and 6 | 1 and 2 | 5 and 6 | 1 and 2 | Single |
| Participants (recordings) | 264 (264) | 203 (203) | 302 (409) | 204 (346) | 252 (252) |
| Age, years: mean ± SD (range) | 47.4 ± 15.9 (18–87) | 52.6 ± 12.3 (31–81) | 48.1 ± 16.2 (18–87) | 52.7 ± 12.3 (31–81) | 47.2 ± 20.8 (21–90) |
| Women, n (%) | 129 (48.9) | 94 (46.3) | 142 (47.0) | 94 (46.1) | 143 (56.7) |
| Segment analysed | Movie (Inscape) | Movie (Inscape) | Movie (Inscape), INIT and LAST halves | TMT control, A and B blocks | Fingertip, left index |
| Segment length, median | 395 s | 176 s | 2 × 200 s | 219 s (recording) | 60 s |
| Measures | Light level, harmonics, waveform | Light level, harmonics, waveform | Shared slow component | TMT times, cross-task prediction | Waveform, damping |

TMT denotes the Trail Making Test and VLF denotes the analysis band of 0.008–0.15 Hz. Thirteen participants contributed to both headset cohorts. All 53 encoding participants were members of the replication cohort.

### 2.2 Signals with differing depth sensitivity

We combined both wavelengths within each of four signal sets. The scalp-weighted set S comprised M0 attenuation, −ln(I/Ĩ), for channels with source–detector separations below 10 mm, where Ĩ denotes median intensity. For separations of 25–40 mm, we selected up to 120 channels with the highest summed median photon counts across wavelengths. We used these channels to calculate M0 attenuation (L0), relative change in M1 (L1) and relative change in M2 (L2). The variance of photon arrival times gives greater weight to late photons, making L2 the most sensitive of these sets to deeper tissue [18,19]. All four sets can include extracerebral contributions.

### 2.3 Cardiac modal analysis

We combined the natural excitation technique with DMD (NExT-DMD). Under broadband excitation, output correlations approximate free-decay responses [26] that can be analysed by delay-embedded DMD [27,28]. This model treats the signals as linear damped modes driven by broadband noise. With white-noise forcing, it is a multivariate Ornstein–Uhlenbeck process whose drift matrix sets the modal frequencies and damping [34,35]. We filtered the signals from 0.6 Hz to 0.45 times the sampling rate and divided them into non-overlapping 20-s windows. Within each window, we standardised the channels, retained four principal components and computed correlations to a lag of 5 s. We used a 1.2-s delay embedding and a rank cap of 12. Eligible poles had frequencies from 0.7 Hz to below 0.48 times the sampling rate, lay within 15% of the pulse-derived cardiac frequency and had damping ratios between −0.05 and 0.9. We selected the eligible pole with the highest energy and summarised its damping ratio by the recording median. We estimated cardiac signal-to-noise ratio (SNR) from the first principal component (PC1). Cardiac forcing is rhythmic and not broadband, so we refer to this quantity as estimated cardiac modal damping and do not interpret it as arterial viscoelasticity. Damping estimates entered the fingertip models. Head damping is reported in Online Resource 2.

### 2.4 Optical features and prediction of chronological age

For each source–detector pair, we filtered each moment from 0.6 Hz to 0.48 times the fNIRS sampling rate. We resampled the pulse channel to the fNIRS clock and formed an analytic reference using the Hilbert transform. Complex regression estimated the amplitude coherent with this reference while allowing for phase differences. We expressed M0 amplitude as a change in attenuation, M1 in picoseconds and M2 in squared picoseconds. At each wavelength, we calculated median amplitudes within five separation bins (10–20, 20–25, 25– 30, 30–35 and 35–40 mm). We omitted separations below 10 mm because photon counts there approached the detector ceiling (approximately 17.7 million counts per sample), which compresses the measured pulse. In the primary cohort, the median proportion of 905-nm channels below 10 mm with a median count of at least 5 million was 0.37 at ages ≤35 years and 0.92 at ages ≥60 years. Pulse quality was the median ratio of coherent M0 amplitude to residual amplitude across the three bins spanning 25–40 mm. Median amplitudes are magnitudes and therefore include noise. We estimated the noise floor by repeating the regression with references shifted by 0.25–0.40 Hz from the cardiac frequency. We also calculated coherent amplitudes by aligning each channel to the phase of its M0 pulse and averaging the complex amplitudes within each bin.

We predicted chronological age from log-transformed features at both wavelengths. The light-level set (16 columns) comprised photon counts in each separation bin, photon counts at 30–35 mm, pulse quality and the SNR of the channels used for the harmonics. The counts at 30–35 mm appeared twice, so this set contained 14 distinct predictors. Results with single copies are in Online Resource 2 (Section S2.16). The harmonic set comprised h2 and h3 (four features, Section 2.5). Three further sets comprised the static mean and variance of photon time of flight (20 features), the noise floors (30 features) and the coherent pulse amplitudes (30 features) in each bin. On the log scale, a multiplicative detector or coupling gain becomes an additive offset. This property follows from the logarithmic representation of products used in Mellin transform analysis [36]. We standardised predictors within training folds and selected the ridge penalty by generalised cross-validation within each training fold. We averaged held-out predictions for each participant over ten repetitions of five-fold cross-validation. We report Pearson r, mean absolute error (MAE) and predictive R² relative to the evaluation sample mean. Age-balanced R² was the median across 200 resamples with equal numbers from decades containing at least five participants.

The main comparison was between the light-level set and the light-level and harmonic sets together. We then added the static time-of-flight set and the coherent amplitudes in sequence. All models used identical folds, and we calculated paired reductions in absolute prediction error. For the combined estimate, we averaged the two values of participants who contributed to both cohorts and resampled the 454 unique participants. A restricted cubic spline with four knots described this reduction as a function of age. To assess transfer, we trained models in one headset cohort and tested them in the other without shared participants. These comparisons were exploratory. Online Resource 2 compares median pulse amplitudes across the three moments with estimates of noise and light level (Section S1.8).

To include uncertainty from model refitting, we repeated five-fold cross-validation 40 times and calculated the corrected resampled t interval [37]. We also repeated the complete cross-validation in 1,000 participant resamples. We repeated the replication analysis without the 13 shared participants. Online Resource 2 describes the analyses restricted to participants aged ≥60 years (Section S1.6).

We assessed consistency of the log third-harmonic ratio at 905 nm with the intraclass correlation coefficient ICC(3,1) for Flow2.2 sessions 5 and 6 and Flow2.1 sessions 1 and 2, restricted to recordings sampled at 4.76 Hz. Limits of agreement were the mean paired difference ± 1.96 SD on the log scale, expressed as ratios.

We obtained 95% confidence intervals (CIs) by the percentile method from 5,000 participant resamples. For prediction errors, these intervals condition on the fitted predictions and exclude uncertainty from model refitting.

### 2.5 Pulse waveform features

We estimated head harmonic ratios from the M0 channels at 10–25 mm with median counts between 0.1 and 5 million, below the range in which the pulse was compressed. We high-pass filtered attenuation at 0.4 Hz and regressed it on the first three harmonics of the cardiac phase, which came from the head pulse signal and was evaluated at the fNIRS sample times. We aligned channels to the phase of their fundamental and averaged them. The ratios h2 and h3 were the amplitudes at twice and three times the cardiac frequency divided by the fundamental amplitude. We estimated the coefficients at the sampled cardiac phases, so the third harmonic did not need to lie below half the sampling rate, and we retained all participants. Recovery above this limit depends on phase accuracy and on separation of the sampled harmonics. Channel SNR was the fundamental amplitude divided by its standard error. We repeated the analysis in the encoding recordings.

After the main results were known, we added two corrections for noise at the third harmonic. First, we estimated local background amplitude (the noise floor) by repeating the regression with an additional reference shifted by ±0.10, ±0.20 or ±0.30 Hz from the third harmonic. We aligned and averaged the channels as for the harmonic itself. The noise-corrected ratio was the square root of the third-harmonic power minus the mean background power, divided by the fundamental amplitude. These frequencies may also contain physiological sidebands of the pulse. Second, the split-half ratio used the real part of the product between the mean complex third harmonic of one random half of the channels and the complex conjugate of the other, averaged over 50 splits. Independent channel noise contributes zero in expectation to this product. We set negative values to zero in both methods. Because corrected values can equal zero, the age models that compared measured and corrected ratios used untransformed h3 and log-transformed h2.

We filtered the head pulse signal from 0.5 Hz to the lower of 4.5 Hz and 0.47 times the sampling rate. Peaks of the first derivative defined beat times. After cubic-spline interpolation to 100 Hz, we formed an ensemble pulse and divided the foot-to-peak time by the beat interval to obtain the rise fraction. Harmonics and spectral entropy estimated from this single pulse channel are reported in Online Resource 2.

To test recovery of the third harmonic at the headset sampling rate, we sampled the 940-nm fingertip signals (200 Hz) at 4.76 Hz and estimated the cardiac phase from a 9.52-Hz copy, as for the headset. The reference was the same regression at 200 Hz. We repeated the test with added noise (standard deviation half the fundamental amplitude), with slow phase error (standard deviation 0.15 rad) and with averaging over one quarter or all of each sampling interval. A manufacturer specification for Flow 2 lists an integration time of 3.5 ms at 4.75 Hz [38], approximately 2% of the sampling interval. The acquisition files did not specify integration time, so we could not verify it for each headset generation.

We filtered fingertip signals at 0.5–8 Hz and calculated harmonic ratios, spectral entropy and rise fraction at each wavelength. We calculated the coefficient of variation of beat intervals as the measure of beat-interval variability. We estimated cardiac damping by NExT-DMD in 20-s windows stepped by 10 s, jointly across wavelengths and separately for each wavelength. We used k-means clustering of log intensities to infer acquisition settings (three clusters, silhouette coefficient 0.39). We adjusted for cluster membership and examined associations within each cluster.

We quantified the distribution of pulsatile amplitude across wavelengths as in an earlier analysis of the same dataset [39]. For this analysis, we applied a fourth-order zero-phase Butterworth filter at 0.5–10 Hz and downsampled to 50 Hz. We defined AC amplitude as the root mean square of the filtered signal and DC intensity as the median unfiltered intensity.

We calculated each wavelength’s share of total AC amplitude and its perfusion index (PI), defined as AC amplitude divided by DC intensity. We then divided each PI by the sum of the four indices. A constant positive multiplicative gain cancels in the AC-to-DC ratio if it scales both components equally.

We fitted separate least-squares slopes to the AC and PI shares using indices 0, 1, 2 and 3 for 660, 730, 850 and 940 nm, respectively. A negative slope indicates larger shares at shorter wavelengths on average. We adjusted age associations for sex, heart rate and inferred acquisition setting, then additionally for log DC intensity at all four wavelengths. In complete cases, we regressed each slope on age, mean arterial pressure, haemoglobin, body mass index and sex, with and without cluster indicators. We estimated mean arterial pressure as diastolic pressure plus one third of pulse pressure. We calculated body mass index as weight in kilograms divided by squared height in metres. We also examined unadjusted correlations within clusters and, descriptively, below age 63 and at ages 63 and above.

The baseline fingertip model used 22 features comprising h2, h3, spectral entropy, rise fraction and damping at each wavelength, joint damping and beat-interval variability. We compared this model with two extensions using the same participants. One added the PI slope alone. The other added six PI features comprising the slope, four normalised shares and the log ratio of PI at 940 nm to PI at 660 nm. We compared the three models on identical folds using the ridge procedure in Section 2.4. We also trained on two intensity clusters and predicted the third, repeating this procedure for each cluster. We summarised paired differences in absolute error using 5,000 participant bootstrap resamples with predictions held fixed. These exploratory comparisons assess sensitivity to feature selection and acquisition conditions. In a separate comparison, the optical reference model included log intensity and SNR at each of the four wavelengths. We assessed the contribution of the four third-harmonic ratios to this model. We also evaluated the PI slope against a reference model combining the optical variables with the waveform and damping features. These two reductions in MAE have different reference models and cannot be added.

### 2.6 Shared slow component and prediction from pulse signals

We divided the movie segment of each 7-min recording into two equal halves (INIT and LAST) of approximately 200 s, as in the prefrontal fNIRS study [32]. For S, L0 and L2, we removed linear trends, applied a fourth-order zero-phase Butterworth filter at 0.008–0.15 Hz to each half and resampled to 4 Hz. The shared slow component was the fraction of standardised channel variance explained by PC1. Modal frequencies, spectral centroids and within-session changes are described in Online Resource 2.

We derived two proxies for systemic physiology from the head pulse signal: beat rate and the logarithm of beat-to-beat pulse amplitude. We regressed both, at lags of 0, 5 and 10 s, out of every channel in the same frequency band and recalculated the shared slow component. As a control for the lost degrees of freedom, we repeated the regression 20 times with the proxies circularly shifted by at least 60 s.

We also tested how well these proxies predicted slow prefrontal total haemoglobin (0.01– 0.05 Hz). In each hemisphere, we selected up to 40 prefrontal channel pairs at 25–40 mm with the highest photon counts. We applied temporal derivative distribution repair and the modified Beer–Lambert law and averaged total haemoglobin across channels. Ridge regression with a fixed penalty predicted this signal from the lagged proxies in four contiguous held-out blocks, with 20-s gaps between training and test data. We compared predictive R² with that of 199 phase-randomised surrogates and used R² minus the surrogate median as the outcome. The analysis protocol was written before these results were computed.

### 2.7 Statistical analysis

We analysed the two headset cohorts separately. We estimated Spearman correlations and calculated partial Spearman correlations as Pearson correlations between rank residuals after adjustment for the stated covariates. For the head waveform analyses, we used the heart rate estimated from the pulse spectrum. We examined sensitivity to SNR and photon counts at 30–35 mm at both wavelengths. For the slow signals, the optical adjustment comprised photon counts, pulse quality and mean time of flight at both wavelengths and module temperature drift. A stricter adjustment added pulse-signal SNR, the fraction of accepted beat intervals, and the photon counts, pulse quality and number of the 10–20 mm channels. For the third harmonic and the shared slow component, a full optical adjustment used the principal components that explained 95% of the variance of the rank-transformed light-level, static time-of-flight and noise features. To test sensitivity to the start of the recording, we removed a further 60 s from the start of each movie segment.

For the families identified in Table 2, we calculated permutation p-values using 20,000 permutations and applied Holm correction within each cohort and family. Families, including those reported in Online Resource 2, comprised cardiac measures, slow modes, coupling scores, fingertip measures and VLF measures within each signal set. We did not adjust across families. We report nominal p-values for exploratory comparisons unless otherwise indicated. For head waveform measures, the prediction outcome and all sensitivity analyses, we used two-sided t approximations with n − k − 2 degrees of freedom, where k is the number of independent covariates.

**Table 2.** Age associations of optical measures.

| **Measure** | **Set / site** | **Primary: partial ρ (p)** | **Replication: partial ρ (p)** | **Covariates** |
|---|---|---|---|---|
| Third-harmonic ratio, 905 nm | Head M0 channels, 10–25 mm | −0.57 (2.1 × 10□<sup>2</sup>□) | −0.35 (2.9 × 10□□) | Sex, HR |
| Third-harmonic ratio, 905 nm, full optical adjustment | Head M0 channels, 10–25 mm | −0.49 (1.7 × 10□<sup>1</sup>□) | −0.24 (8.1 × 10□□) | Sex, HR, light level, time of flight, noise |
| Third-harmonic ratio, 905 nm, noise-corrected | Head M0 channels, 10–25 mm | −0.55 (2.3 × 10<sup>−22</sup>) | −0.35 (3.9 × 10□□) | Sex, HR |
| Third-harmonic ratio, 690 nm | Head M0 channels, 10–25 mm | −0.56 (8.0 × 10<sup>−23</sup>) | −0.33 (1.2 × 10□□) | Sex, HR |
| Rise fraction | Head pulse channel | 0.16 (0.012) | 0.21 (0.0024) | Sex, HR |
| VLF PC1 fraction, INIT | Head, deep-weighted set (7-min) | 0.37 (0.0005□) | — | Sex, HR, headset |
| VLF PC1 fraction, LAST | Head, deep-weighted set (7-min) | 0.44 (0.0005□) | — | Sex, HR, headset |
| Prediction of slow total haemoglobin from beat rate and pulse amplitude | Head, prefrontal (7-min) | 0.22 (0.0001) | — | Sex, HR, headset |
| Third-harmonic ratio | Fingertip (mean of 4 wavelengths) | −0.61 (< 0.001□) | — | Sex, HR, acquisition setting |
| Second-harmonic ratio | Fingertip | −0.36 (< 0.001□) | — | Sex, HR, acquisition setting |
| Rise fraction | Fingertip | 0.45 (< 0.001□) | — | Sex, HR, acquisition setting |

Values are partial Spearman correlations with age. The superscript □ denotes Holm-adjusted permutation p-values within the indicated family. Other p-values are nominal. The primary column also contains results from the independent fingertip sample and the pooled 7-min VLF sample. HR and VLF denote heart rate and very low frequency, respectively. Measures reported in Online Resource 2 are not shown.

We estimated the cross-sectional difference in the third harmonic per decade of age with the Theil–Sen slope and expressed it relative to the median at ages ≤40 years. We described results in participants aged ≤35, 36–59 and ≥60 years without formal comparison. We tested departures from linear age associations with natural cubic splines (four knots).

Online Resource 2 describes the analysis of TMT performance (Section S1.11). We performed the analyses in Python using NumPy, SciPy, pandas and h5py and generated the figures in MATLAB (MathWorks) and Python (Matplotlib)(Online Resource 2, Section S2.16).

## 3 Results

### 3.1 Cohorts

The primary and replication cohorts included 264 and 203 participants, respectively, with 454 unique individuals (Table 1). Mean age was 47.4 ± 15.9 years in the primary cohort and 52.6 ± 12.3 years in the replication cohort. The cohorts included 129 and 94 women, respectively. Median analysed movie durations were 395 and 176 s. The fingertip sample included 252 participants (143 women) with a mean age of 47.2 ± 20.8 years and a median recording duration of 60 s. Among 203 participants with paired movie and task data, TMT completion times correlated positively with age (ρ = 0.36 for TMT-A and 0.46 for TMT-B). The age correlation for log(TMT-B/TMT-A) was 0.25.

### 3.2 Pulse morphology at the head

The third-harmonic ratio was smaller at older ages in both headset cohorts after adjustment for sex and heart rate (905 nm, partial ρ = −0.57, n = 264, and −0.35, n = 203, Fig. 1a, c and Table 2). The associations persisted after the full optical adjustment for light level, photon time of flight and noise across separations (−0.49 and −0.24, both p < 0.001) and were similar at 690 nm (−0.56 and −0.33, and −0.38 and −0.24 after full adjustment). Estimates were also similar in participants whose first three harmonics remained at least 0.1 Hz apart after sampling (−0.60, n = 226, and −0.34, n = 170) and after removal of a further 60 s from the start of the movie segment (−0.58 and −0.37). During paired-associate encoding, the partial correlation was −0.61 (n = 53, p < 0.001). The rise fraction increased with age in both cohorts (partial ρ = 0.16 and 0.21) and showed similar associations after SNR adjustment (0.17 and 0.19).

**Fig. 1.**
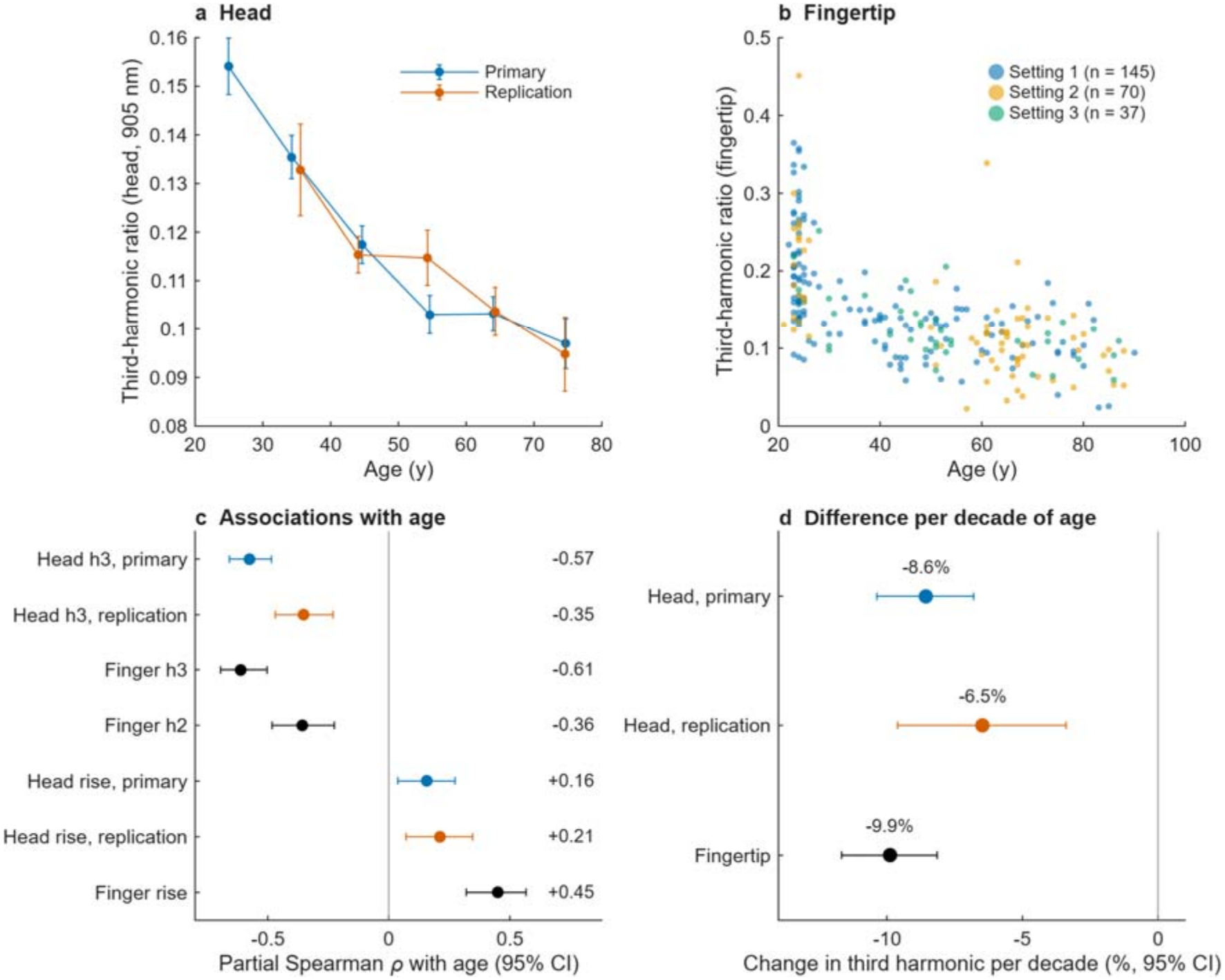
Pulse shape at the head and fingertip. (a) Head third-harmonic ratio at 905 nm by age decade in each cohort (mean ± standard error of the mean, SEM). (b) Mean fingertip third-harmonic ratio across four wavelengths by age and inferred acquisition setting. (c) Partial Spearman correlations with age and 95% bootstrap confidence intervals adjusted for sex and heart rate and, at the fingertip, acquisition setting. The labels h2 and h3 denote the second- and third-harmonic ratios. Rise denotes foot-to-peak time divided by the beat interval. (d) Cross-sectional difference in the third harmonic per decade of age relative to the median at ages ≤40 years, with 95% confidence intervals.

The log third-harmonic ratio had an ICC(3,1) of 0.79 between sessions in Flow2.2 (95% CI 0.64 to 0.91, 73 pairs) and 0.48 in Flow2.1 (0.32 to 0.67, 143 pairs, Fig. 2a). The rank correlations were 0.79 and 0.73. The 95% limits of agreement corresponded to ratios of 0.69 to 1.42 and 0.46 to 2.49. Ratios during encoding correlated with those during movie viewing in the same participants (Spearman ρ = 0.84, n = 53, Fig. 2b).

**Fig. 2.**
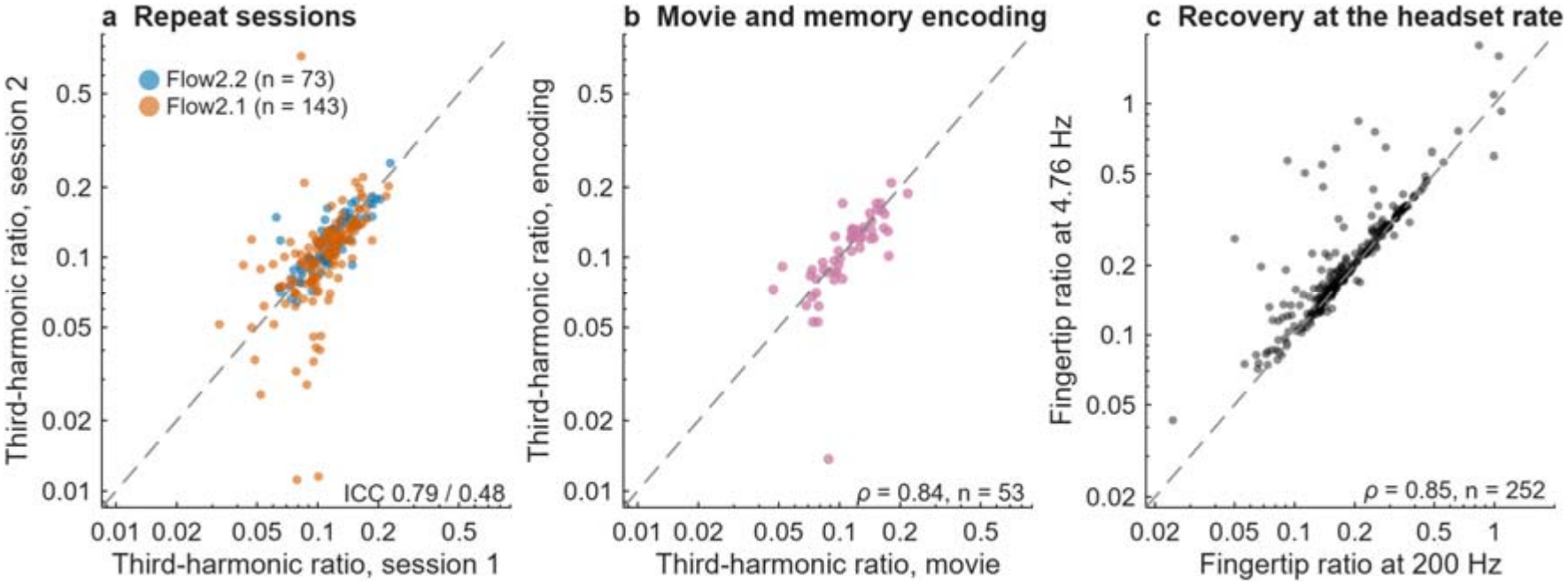
Repeatability and recovery of the third harmonic. (a) Head third-harmonic ratio at 905 nm at repeat visits. The label gives ICC(3,1) for Flow2.2 / Flow2.1. (b) Head ratio during movie viewing (sessions 1 and 2) and paired-associate encoding (sessions 3 and 4). (c) Fingertip ratio at 940 nm recovered from samples at the headset rate (4.76 Hz) versus the 200-Hz reference. Labels in panels b and c give Spearman correlations. Axes are logarithmic. Dashed lines indicate identity.

In the 252 fingertip recordings sampled at the headset rate, the recovered third-harmonic ratio had a median ratio to the 200-Hz reference of 1.04 and a rank correlation of 0.85 (Fig. 2c).

The rank correlation was 0.76 with added noise, 0.82 with phase error and 0.85 with averaging over one quarter of the sampling interval. Recovery error is shown in Fig. S4 (Online Resource 2).

### 3.3 Pulse morphology and wavelength profiles at the fingertip

At the fingertip, the third-harmonic ratio correlated inversely with age (ρ = −0.64, Fig. 1b, c). After adjustment for sex, heart rate and inferred acquisition setting, the partial correlation was −0.61 (Holm p < 0.001). Estimates were similar across settings (−0.63, −0.59 and −0.58) and wavelengths (−0.63 to −0.60). The partial correlation was −0.55 after further adjustment for SNR and −0.44 after including systolic blood pressure. The second-harmonic ratio and spectral entropy were lower at older ages (partial ρ = −0.36 and −0.37), whereas the rise fraction was higher (0.45 before and 0.37 after additional SNR adjustment). Relative to the median at ages ≤40 years, the third harmonic was 9.9% lower per decade of age at the fingertip (95% CI 8.1 to 11.7), compared with 8.6% (6.8 to 10.4) and 6.5% (3.4 to 9.6) at the head (Fig. 1d).

The mean 940-nm share of total pulsatile amplitude was 0.284 in participants aged ≤35 years (n = 95) and 0.137 in those aged ≥60 years (n = 86). The AC share slope correlated inversely with age (ρ = −0.76). After adjustment for sex, heart rate and inferred acquisition setting, the partial correlation was −0.73. For the PI slope, the unadjusted and adjusted correlations were −0.68 and −0.65, respectively. Further adjustment for log intensity at each wavelength yielded a partial correlation of −0.60.

In the complete-case analysis (167 of 252 participants), age was inversely associated with both the AC slope (t = −7.6) and the PI slope (t = −5.3) after adjustment for mean arterial pressure, haemoglobin, body mass index and sex. The corresponding t statistics were −7.0 and −5.6 after adding cluster indicators.

In matched folds, the 22-feature fingertip model yielded r = 0.60 and MAE of 12.58 years. Adding the PI slope increased r to 0.71 and reduced MAE by 1.86 years (95% CI 1.02 to 2.69). Adding all six PI features yielded r = 0.72 and reduced MAE by 1.77 years (95% CI 0.89 to 2.66). In a separate model, adding heart rate and sex to the baseline features yielded r = 0.69 (Table 3).

**Table 3.** Age prediction, repeatability and cross-task correlations

| **Model** | **n** | **r** | **MAE (years)** | **R<sup>2</sup>** | **Age-balanced R<sup>2</sup> or other estimate** |
|---|---|---|---|---|---|
| Head light level, primary (cross-validated) | 264 | 0.65 | 9.4 | 0.42 | 0.48 |
| Head light level and harmonics, primary (cross-validated) | 264 | 0.72 | 8.6 | 0.52 | 0.58 |
| Head light level, replication (cross-validated) | 203 | 0.60 | 8.2 | 0.36 | 0.45 |
| Head light level and harmonics, replication (cross-validated) | 203 | 0.62 | 8.0 | 0.38 | 0.48 |
| Head light level and harmonics, Flow2.2 → Flow2.1 transfer | 190 | 0.55 | 8.5 | 0.15 | Mean offset −2.2 years |
| Head light level and harmonics, Flow2.1 → Flow2.2 transfer | 251 | 0.64 | 9.3 | 0.39 | Mean offset 1.8 years |
| Head third harmonic, retest Flow2.2 sessions 5–6 | 73 | — | — | — | ICC(3,1) = 0.79 |
| Head third harmonic, retest Flow2.1 sessions 1–2 | 143 | — | — | — | ICC(3,1) = 0.48 |
| Head third harmonic, movie viewing and encoding | 53 | — | — | — | Spearman ρ = 0.84 |
| Fingertip, waveform and damping (matched folds) | 252 | 0.60 | 12.6 | 0.34 | — |
| Fingertip, baseline plus PI slope (matched folds) | 252 | 0.71 | 10.7 | 0.50 | — |
| Fingertip, baseline plus PI profile (matched folds) | 252 | 0.72 | 10.8 | 0.50 | — |
| Fingertip waveform and damping + HR and sex | 252 | 0.69 | 12.1 | 0.47 | 0.33 |
| Fingertip, waveform and damping (held-out clusters) | 252 | 0.51 | 14.7 | 0.24 | 0.11 |
| Fingertip, baseline plus PI slope (held-out clusters) | 252 | 0.72 | 11.2 | 0.51 | — |
| Fingertip, baseline plus PI profile (held-out clusters) | 252 | 0.63 | 13.1 | 0.37 | — |

MAE is mean absolute error and ICC is the intraclass correlation coefficient. HR and PI denote heart rate and perfusion index, respectively. Light level comprises photon counts by separation, photon counts at 30–35 mm, pulse quality and SNR. Transfer excludes 13 participants shared by the headset cohorts. The three matched-fold fingertip models used identical splits. Held-out cluster rows pool predictions across the three inferred settings. The final column reports age-balanced R<sup>2</sup> where available or the indicated statistic. Dashes indicate metrics not reported.

Light level at the fingertip was also related to age. A model of log intensity and SNR at the four wavelengths yielded MAE of 15.84 years. Adding the third-harmonic ratios reduced MAE by 2.41 years (95% CI 1.20 to 3.51). Adding the PI slope to a model of light, waveform and damping features reduced MAE by 2.30 years (1.43 to 3.22). After adjustment for sex, heart rate, acquisition setting and these light features, the partial correlation with age was −0.50 for the third harmonic and −0.58 for the PI slope (both p < 0.001).

When each intensity cluster was held out in turn, pooled MAE was 14.67 years for the baseline model, 11.23 years with the PI slope and 13.14 years with all six PI features. Section 4.3 discusses the cluster-specific estimates.

### 3.4 Age prediction at the head

Photon counts at 905 nm increased with age at all separations (partial ρ from 0.42 to 0.58 in the primary cohort and from 0.15 to 0.52 in the replication cohort). Adding photon counts by separation to photon counts at 30–35 mm, pulse quality and SNR reduced MAE by 1.44 years (95% CI 0.86 to 1.99) in the primary cohort and 1.41 years (0.68 to 2.11) in the replication cohort (Fig. 3a). Adding the harmonics to this light-level model reduced MAE by 0.80 years (0.27 to 1.32) in the primary cohort and 0.24 years (−0.19 to 0.67) in the replication cohort. Across the 454 unique participants, the reduction was 0.55 years (0.20 to 0.90, Fig. 3b).

**Fig. 3.**
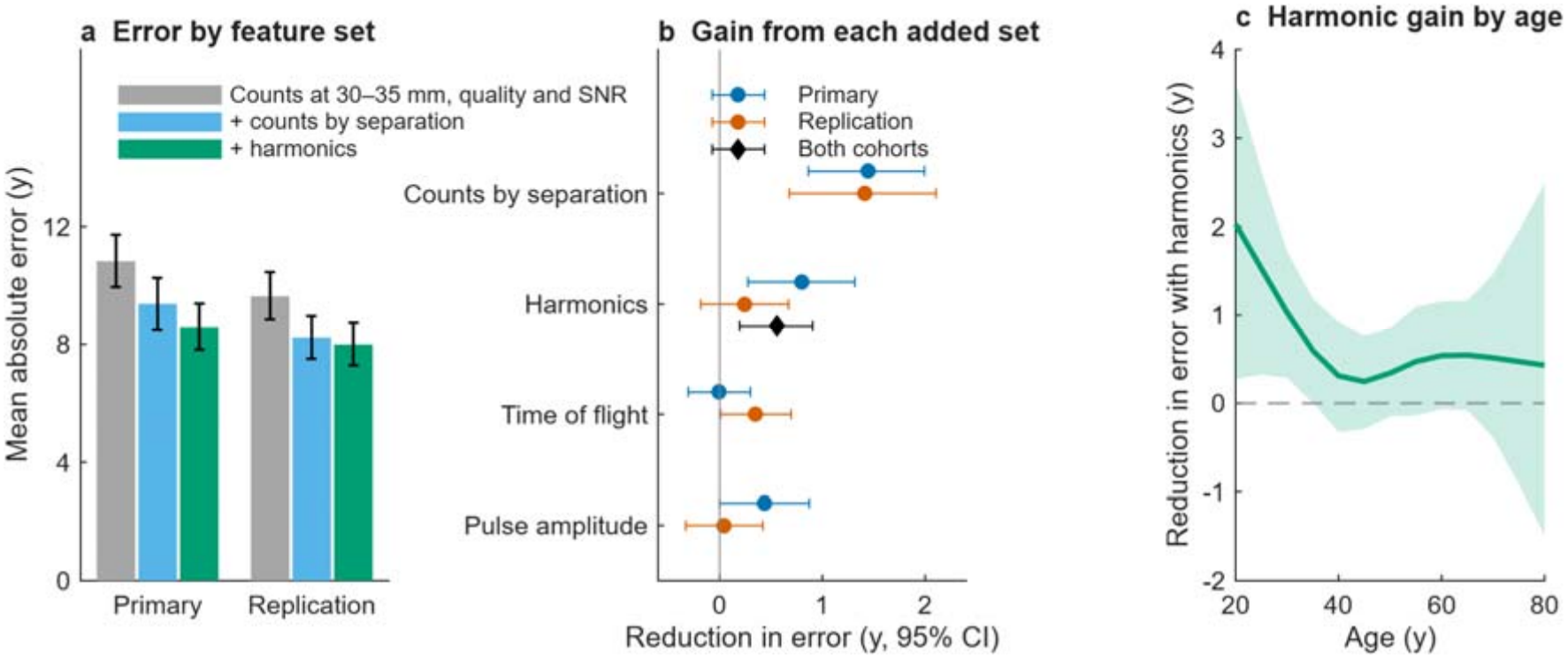
Age prediction from light level and pulse features at the head. (a) MAE of models using photon counts at 30–35 mm, pulse quality and SNR, with photon counts by separation added, and with the harmonics added. (b) Reduction in MAE from each feature set added in sequence: photon counts by separation, harmonics, static mean and variance of photon time of flight, and coherent pulse amplitude. The diamond shows the estimate for the harmonics across 454 unique participants. (c) Reduction in absolute error with the harmonics as a function of age (restricted cubic spline). Error bars and shading show 95% bootstrap confidence intervals.

Predictive R² increased from 0.42 to 0.52 and from 0.36 to 0.38, respectively (Table 3). In exploratory comparisons, the third harmonic accounted for this improvement. It reduced MAE by 0.63 years beyond light level and the second harmonic across both cohorts (95% CI 0.32 to 0.94, Online Resource 2, Section S2.16).

With refitting uncertainty included, the corrected resampled t estimates of the reduction were 0.80 years (95% CI 0.23 to 1.38) and 0.30 years (−0.17 to 0.77). When trained on Flow2.2 and tested on 190 independent Flow2.1 participants, the model with harmonics yielded r = 0.55 and MAE of 8.5 years. When trained on Flow2.1 and tested on 251 independent Flow2.2 participants, it yielded r = 0.64 and MAE of 9.3 years. The harmonics reduced transfer error by 0.31 years (−0.51 to 1.10) and 0.56 years (0.28 to 0.84), respectively.

The estimated reduction in error with harmonics was 2.0 years at age 20 (95% CI 0.3 to 3.6), 0.3 years at age 40 (−0.3 to 0.9) and 0.5 years at age 60 (−0.1 to 1.2, Fig. 3c). The variation with age was not statistically significant (p = 0.30). Online Resource 2 reports prediction at ages ≥60 years (Section S2.10 and Table S6).

### 3.5 Shared slow component in deep-weighted head signals

During the 7-min movie recordings, older participants showed a larger shared slow component in the deep-weighted set L2 (Fig. 4a). After adjustment for sex, heart rate and headset, partial correlations with age were 0.37 at INIT and 0.44 at LAST (both Holm p < 0.001). After optical adjustment, they were 0.16 (p = 0.005) and 0.24 (p < 0.001).

**Fig. 4.**
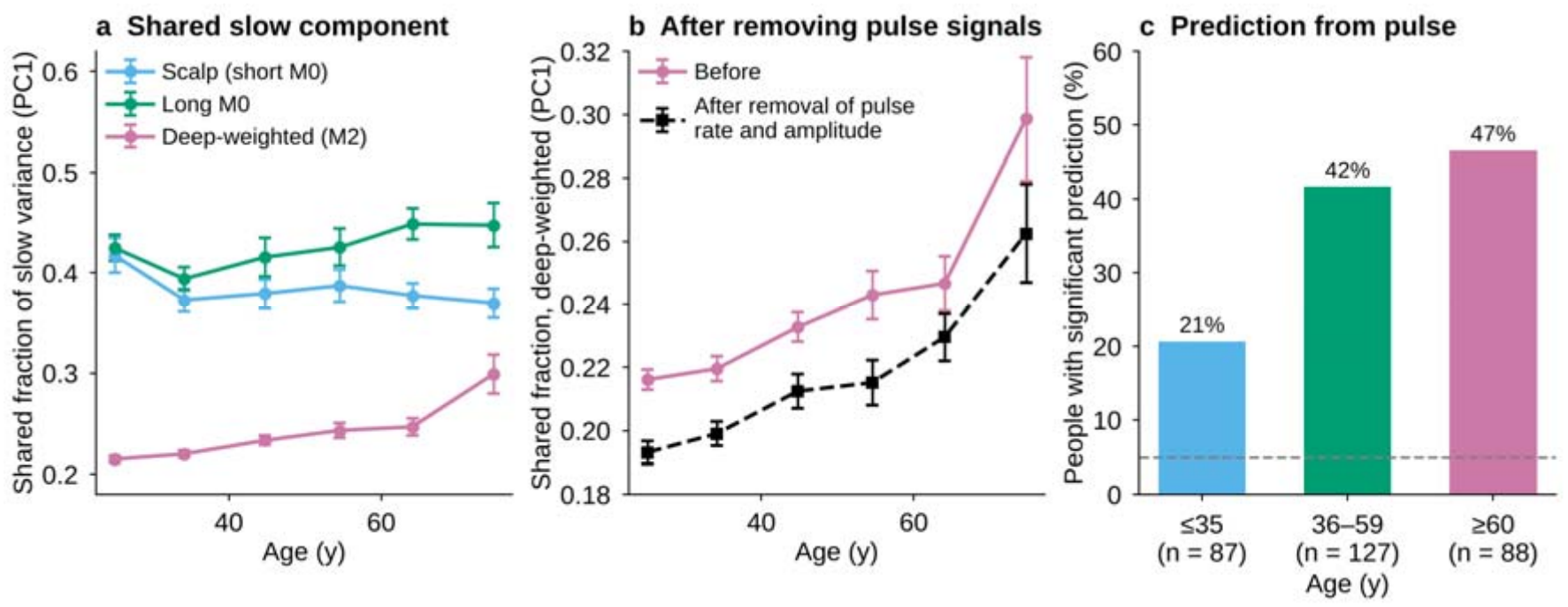
Slow head signals during 7-min movie recordings. (a) Shared slow component (PC1 fraction at INIT) by age decade. S, L0 and L2 denote short-channel M0, long-channel M0 and long-channel M2, respectively. (b) Shared slow component in L2 before and after removal of beat rate and pulse amplitude. Panels a and b show means ± SEM. (c) Percentage of participants whose slow prefrontal total haemoglobin was predicted by beat rate and pulse amplitude above the surrogate threshold. The dashed line indicates 5%.

In a separate sensitivity analysis, excluding another 60 s from the start of the movie segment yielded partial correlations of 0.33 in both halves before optical adjustment. Section 4.4 discusses the estimates after full optical adjustment for the full and shortened segments. In matched calculations, partial correlations before and after regression of beat rate and pulse amplitude from each channel were 0.36 and 0.37 at INIT and 0.43 and 0.35 at LAST (all p < 0.001, Fig. 4b). With circularly shifted proxies, they were 0.42 and 0.47.

Beat rate and pulse amplitude also predicted slow prefrontal total haemoglobin better at older ages (partial ρ = 0.22, p < 0.001). The estimate was 0.20 (p < 0.001) after the stricter adjustment for optical and signal-quality covariates. Prediction exceeded the surrogate threshold (p ≤ 0.05) in 21% of participants aged ≤35 years, 42% of those aged 36–59 years and 47% of those aged ≥60 years (Fig. 4c). Modal frequency and damping estimates are reported in Online Resource 2.

### 3.6 Noise correction of the third harmonic

At 905 nm, the third harmonic exceeded its noise floor by a median factor of 35.8 in the primary cohort and 23.6 in the replication cohort (Fig. 5a). At 690 nm, the corresponding factors were 14.6 and 8.2. After noise correction, the partial correlations with age at 905 nm were −0.55 and −0.35, compared with −0.57 and −0.35 as measured (Fig. 5b). The split-half estimates were −0.57 and −0.35. The noise-corrected associations persisted after the full optical adjustment (−0.49 and −0.24) and after the noise floor of the third harmonic was added to that adjustment (−0.48, p < 0.001, and −0.21, p = 0.004). During paired-associate encoding, the noise-corrected partial correlation was −0.56 (n = 53, p < 0.001). After noise correction, the ratio was 8.6% and 6.4% lower per decade of age.

**Fig. 5.**
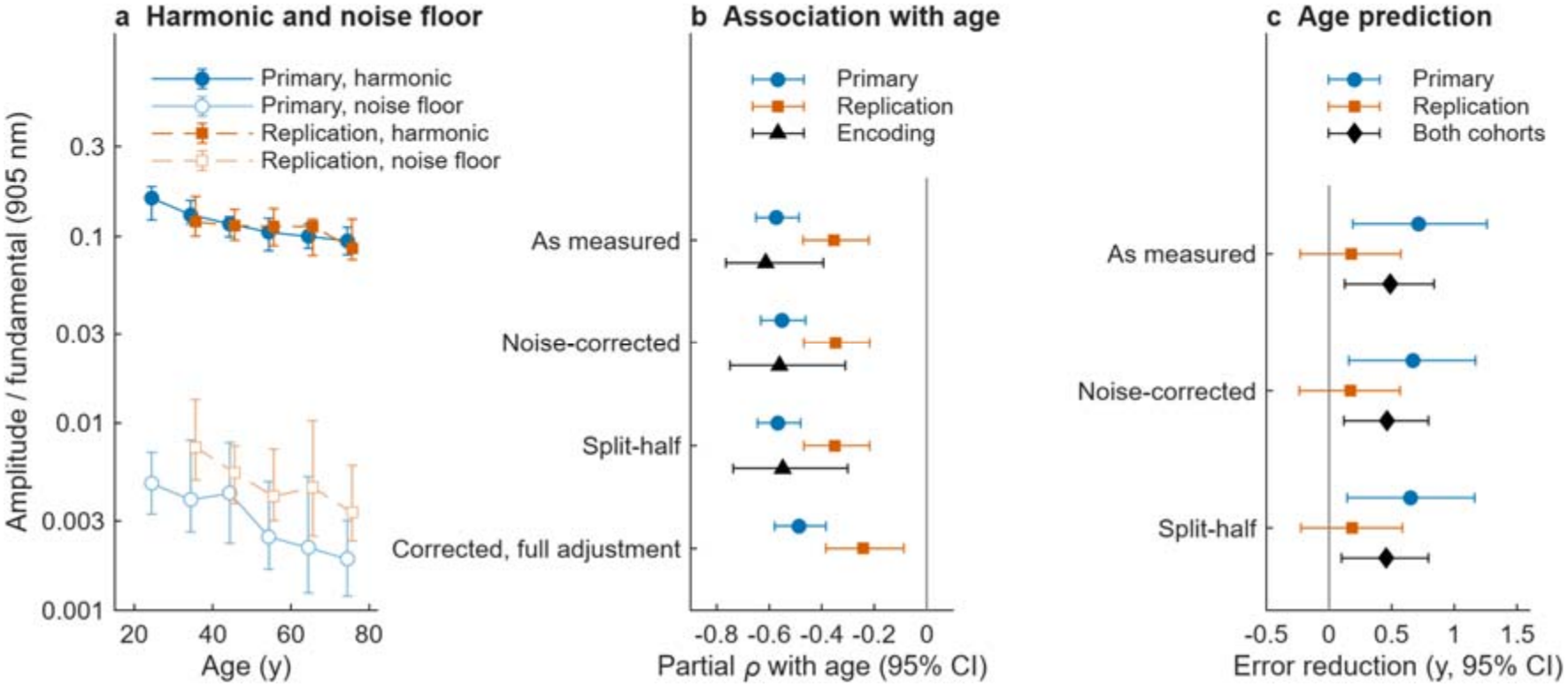
Noise correction of the head third harmonic at 905 nm. (a) Third-harmonic ratio and its noise floor by age decade on a logarithmic scale (median and interquartile range, decades with at least five participants). The final bin includes all participants aged 70 years or older. (b) Partial Spearman correlations with age adjusted for sex and heart rate, and additionally for light level, photon time of flight and noise in the lowest row. (c) Reduction in MAE when harmonics are added to light level, with third-harmonic ratios entered as measured, after noise correction and from split channel halves (untransformed). Diamonds show 454 unique participants. Panels b and c show 95% bootstrap confidence intervals, with covariate scores and fitted predictions held fixed.

Adding the harmonics with noise-corrected third-harmonic ratios to light level reduced MAE by 0.46 years across the 454 participants (95% CI 0.12 to 0.79), compared with 0.49 years (0.12 to 0.84) for the same model with measured ratios (Fig. 5c). The reductions with corrected ratios were 0.67 years (0.16 to 1.17) in the primary cohort and 0.17 years (−0.24 to 0.57) in the replication cohort. Table S8 (Online Resource 2) reports further variants.

## 4 Discussion

### 4.1 Principal findings

The third-harmonic ratio was smaller at older ages in both headset cohorts, during two tasks and at the fingertip. The estimated ratio was 6.5–9.9% lower per decade of age across samples. At the head, the association persisted after adjustment for light level, photon time of flight and noise and was similar after correction for noise at the harmonic frequency. Pulse harmonics improved age prediction beyond light level across the 454 head participants and beyond light level and signal quality at the fingertip. The wavelength distribution of pulsatility added further information at the fingertip. The fingertip comparisons used different reference models and a separate population, which precludes ranking the two sites by their prediction errors.

Slow head signals showed a further age difference. Older participants had a larger shared component in deep-weighted signals, and this association remained after removal of pulse rate and pulse amplitude, although it was weaker after full optical adjustment. The same pulse signals predicted slow prefrontal haemoglobin more consistently at older ages.

### 4.2 Light level, time of flight and pulse amplitude

Older adults show less attenuation of pulsatile flow along cerebral arteries [6], and excessive pulsatility has been associated with microvascular injury [1,2]. Optical studies have related pulse amplitude and transit time to age [10]. However, source–detector distance does not map directly onto arterial position. Signal amplitude at short separations also depends on the detector. More light reached the 905-nm channels below 10 mm in older participants, so a smaller pulse in these channels can reflect compression near the detector ceiling. We therefore restricted the analysis to 10–40 mm. Amplitude ratios between separations depended on wavelength and are reported in Online Resource 2.

Photon counts increased with age, and their distribution across separations predicted age better than counts at a single distance. Hair, skin, scalp, skull and brain atrophy can all alter light level, and we could not separate them. Optical ageing measures therefore need adjustment for light level across the full range of separations.

Noise can inflate the magnitude of a small harmonic. The noise floor relative to the fundamental was higher in younger participants, who had lower photon counts, and could therefore contribute to their larger ratios. Removing the noise power or using independent channel halves left the age associations almost unchanged, which makes this explanation unlikely for the measured effect. Pulse amplitudes across the three moments shared most of their predictive information with light level and noise and are reported in Online Resource 2 (Section S2.12).

The improvement in prediction with harmonics was clear in the primary cohort and in the combined sample. In the replication cohort, the estimate was smaller and its interval included zero. Replication recordings were shorter (median 176 s versus 395 s) and covered a narrower age range, and the harmonic was less repeatable on that headset. Repeat ratios differed by factors of up to 1.4 in Flow2.2 and 2.5 in Flow2.1 at the limits of agreement.

Across headsets, a correlation of 0.55 coexisted with predictive R² of 0.15. Clinical interpretation requires external calibration and quantification of within-person error.

### 4.3 Pulse morphology and wavelength profiles

Arterial stiffness and wave reflection can influence pulse shape [11,12]. A smaller third harmonic relative to the fundamental is compatible with a smoother pulse, although it does not identify the mechanism. The similar direction of the association in separate head and fingertip samples, together with previous work on head-site PPG [40], supports testing this feature in simultaneous multisite recordings. The head association persisted after adjustment for light level, time of flight and noise in both cohorts. Online Resource 2 reports harmonics estimated from the single pulse channel (Section S2.1).

Recovery of the third harmonic from 4.76-Hz samples relies on an accurate cardiac phase and on short optical integration. Recovery was poor when each sample averaged the full sampling interval (rank correlation 0.39). The manufacturer lists a much shorter integration time, and the head ratios did not show the decline with heart rate expected from averaging over the full interval (Online Resource 2). Limits of agreement with the reference were wide (ratios of 0.55 to 2.39), mainly because of recordings with irregular beat intervals. Recovered ratios were slightly too large at older ages (partial ρ = 0.19 between log error and age), which could attenuate an inverse association with age if the same bias occurred in the head recordings. The test used fingertip signals and cannot reproduce every property of the headset.

The earlier preprint examined wavelength-specific pulse amplitudes in the same fingertip sample [39]. The three intensity clusters differed in mean age (41.5, 55.9 and 53.3 years, Kruskal–Wallis p = 4 × 10 ). The inverse association of age with the PI slope persisted after adjustment for cluster membership and log intensity.

The PI slope alone captured much of the predictive information in the six-feature profile. The four shares sum to one and the slope is a linear combination of them. The six features therefore provide overlapping information. The pooled reduction in prediction error also concealed variation across clusters. The PI slope correlated with age at ρ = −0.73 (n = 145), −0.63 (n = 70) and −0.11 (n = 37). When each cluster was held out, adding the slope reduced MAE by 3.74 and 5.18 years in the two largest clusters and increased it by 0.99 years in the smallest (95% CI for the reduction −3.46 to 1.43). Estimates from the smallest cluster were imprecise. Independent recordings under controlled acquisition conditions are needed to assess generalisability.

In an exploratory split at age 63 years, the AC slope correlated with age at ρ = −0.82 below age 63 (n = 179) and 0.24 at ages 63 and above (n = 73). The corresponding PI correlations were −0.67 and 0.12. A natural cubic spline also supported a nonlinear association between age and the PI slope (p < 0.001). The split was descriptive and does not establish a physiological breakpoint. A lower pulse share at longer wavelengths cannot by itself localise a vascular change to superficial tissue. The head and fingertip measurements differ in optical geometry and anatomical sampling, and the two samples were independent.

### 4.4 Slow head signals and modal measures

A larger shared slow component is compatible with a redistribution of slow haemodynamic power at older ages [24,25]. It can reflect either a stronger common signal or less independent channel variance. The association remained after removal of pulse rate and pulse amplitude, although these proxies capture only part of systemic physiology. Optical adjustment weakened it. After the full optical adjustment for light level, time of flight and noise, partial correlations were 0.09 at INIT (p = 0.14) and 0.15 at LAST (p = 0.014). After exclusion of another 60 s from the start of the movie segment, they were 0.07 and 0.11 (Online Resource 2, Section S2.13). Higher light level lowers channel noise and can increase the shared fraction. This adjustment may also remove age-related variance.

Prediction of slow haemoglobin from pulse signals was related to age as strongly in the 10– 20 mm channels (partial ρ = 0.22) as in the 25–40 mm channels. It therefore reflects physiology shared by superficial and deeper tissue. Beat rate alone retained an age association (0.15, p = 0.010), whereas pulse amplitude alone did not (0.03, p = 0.56). The outcome was not repeatable within individuals across sessions (Spearman ρ = 0.06, n = 107), which restricts it to group comparisons.

Online Resource 2 reports modal frequency, cardiac modal damping and slow-rhythm coupling (Sections S2.2–S2.4 and S2.11). These estimates depended on the number of retained modes, the filtering sequence or SNR, so we do not draw physiological conclusions from them.

Our previous study reported a within-session increase in the mean modal frequency of prefrontal total haemoglobin during a repeated Mini-Cog sequence [32]. In the present 16-channel prefrontal analysis with short-separation regression, the estimated changes were small during encoding and movie viewing (Online Resource 2, Section S2.5). Differences in task, instrument, montage, duration and preprocessing preclude a direct replication test. In a separate analysis of the movie recordings, changes in mean modal frequency in S, L0 and L2 depended (Online Resource 2, Section S2.11).

### 4.5 Limitations and future directions

The head and fingertip data came from separate samples, precluding within-person comparisons between sites. Thirteen participants contributed to both headset cohorts. We excluded them from the transfer test, but the two within-cohort analyses were partially dependent. The prediction models were developed in these datasets and require confirmation in new recordings. A participant bootstrap that refitted the models gave wider intervals for the reduction in error with harmonics (0.18 to 1.45 years and −0.32 to 0.90 years, Online Resource 2). Models trained across adulthood underestimated age in participants aged ≥60 years by means of 9.8 and 8.2 years in the two cohorts. Within the group aged ≥60 years, the third harmonic had a weaker association with age (pooled partial ρ = −0.17, 95% CI −0.31 to −0.03) and the harmonics added little to prediction (0.01 years, 95% CI −0.08 to 0.09, in models trained at these ages, Online Resource 2, Section S2.10). Hardware, session schedule and age distribution differed between cohorts. Within-family Holm correction leaves additional uncertainty across the many outcome families examined. We inferred fingertip acquisition settings from the full sample. Holding out intensity clusters tests sensitivity to those groupings and does not establish performance on a new device. Only 167 participants had complete clinical covariates. Selection into this subset may have affected the regression estimates.

The noise correction assumes that noise at nearby frequencies represents noise at the third harmonic. It would not remove interference that is locked to the cardiac phase, and the split-half estimate would not remove noise shared between channels.

The head dataset lacked direct measurements of blood pressure, electrocardiography and respiration. Without structural imaging, we could not quantify the contributions of scalp thickness, skull geometry, atrophy or cerebrospinal fluid. We found no clear association between the optical measures and TMT performance (Online Resource 2, Section S2.15). Associations may differ in populations with greater vascular burden [4,5,8]. Prospective studies could combine multisite optical recordings with arterial pressure, electrocardiography, respiration, end-tidal CO and structural imaging. Incorporating measured systemic inputs into the dynamic model would allow their contribution to be tested directly [29,32].

## 5 Conclusions

The third-harmonic ratio of the optical pulse was smaller at older ages at the head and fingertip. The head association was present in two headset cohorts and during two tasks, and it persisted after adjustment for light level, photon time of flight and noise. Pulse harmonics improved age prediction beyond light level in the combined head cohorts and at the fingertip, where the wavelength distribution of perfusion index added further information. These findings support pulse morphology as a candidate optical marker of adult age. Future studies should test whether it predicts independently measured arterial stiffness or cognitive decline beyond age, blood pressure and tissue optics.

## Declarations

### Ethics approval

This secondary analysis used de-identified public datasets collected under the original investigators’ institutional ethics approvals. No new data were collected.

### Consent to participate

Informed consent was obtained by the original investigators.

### Data availability

The Kernel Cognitive Aging dataset is available from OpenNeuro (https://doi.org/10.18112/openneuro.ds009191.v1.0.1). The Hb-PPG dataset is available from figshare (https://doi.org/10.6084/m9.figshare.22256143.v6). Derived per-recording and summary tables are provided in Online Resource 1.

### Declaration of AI-assisted technologies

Claude (Anthropic) was used to assist with code development, and ChatGPT (OpenAI) was used to assist with manuscript editing. The author reviewed the outputs and takes full responsibility for the accuracy, integrity and content of the manuscript.

### Code availability

Online Resource 1 contains the Python analysis scripts, MATLAB figure code and derived data, including paired model comparisons and estimates for each held-out cluster. Online Resource 2 contains the supplementary methods and results and a list of all analyses performed.

### Author contributions

A.D. conceived the study, performed the analyses, interpreted the results and wrote the manuscript.

## References

1. Mitchell GF, van Buchem MA, Sigurdsson S, Gotal JD, Jonsdottir MK, Kjartansson Ó, et al. Arterial stiffness, pressure and flow pulsatility and brain structure and function: the Age, Gene/Environment Susceptibility–Reykjavik study. Brain. 2011;134:3398–407. 10.1093/brain/awr253

2. Wagshul ME, Eide PK, Madsen JR. The pulsating brain: A review of experimental and clinical studies of intracranial pulsatility. Fluids Barriers CNS. 2011;8:5. 10.1186/2045-8118-8-5

3. Tsao CW, Seshadri S, Beiser AS, Westwood AJ, Decarli C, Au R, et al. Relations of arterial stiffness and endothelial function to brain aging in the community. Neurology. 2013;81:984–91. 10.1212/WNL.0b013e3182a43e1c

4. Meyer ML, Palta P, Tanaka H, Deal JA, Wright J, Knopman DS, et al. Association of Central Arterial Stiffness and Pressure Pulsatility with Mild Cognitive Impairment and Dementia: The Atherosclerosis Risk in Communities Study-Neurocognitive Study (ARIC- NCS). J Alzheimers Dis JAD. 2017;57:195–204. 10.3233/JAD-161041

5. Rouch L, Cestac P, Sallerin B, Andrieu S, Bailly H, Beunardeau M, et al. Pulse Wave Velocity Is Associated With Greater Risk of Dementia in Mild Cognitive Impairment Patients. Hypertension [Internet]. 2018 [cited 2018 Sept 22]; https://www.ahajournals.org/doi/10.1161/HYPERTENSIONAHA.118.11443. Accessed 22 Sept 2018

6. Zarrinkoob L, Ambarki K, Wåhlin A, Birgander R, Carlberg B, Eklund A, et al. Aging alters the dampening of pulsatile blood flow in cerebral arteries. J Cereb Blood Flow Metab. 2016;36:1519–27. 10.1177/0271678X16629486

7. Gorelick PB, Scuteri A, Black SE, Decarli C, Greenberg SM, Iadecola C, et al. Vascular contributions to cognitive impairment and dementia: a statement for healthcare professionals from the american heart association/american stroke association. Stroke. 2011;42:2672–713. 10.1161/STR.0b013e3182299496

8. Toth P, Tarantini S, Csiszar A, Ungvari Z. Functional vascular contributions to cognitive impairment and dementia: mechanisms and consequences of cerebral autoregulatory dysfunction, endothelial impairment, and neurovascular uncoupling in aging. Am J Physiol Heart Circ Physiol. 2017;312:H1–20. 10.1152/ajpheart.00581.2016

9. Tarantini S, Tran CHT, Gordon GR, Ungvari Z, Csiszar A. Impaired neurovascular coupling in aging and Alzheimer’s disease: Contribution of astrocyte dysfunction and endothelial impairment to cognitive decline. Exp Gerontol. 2017;94:52–8. 10.1016/j.exger.2016.11.004

10. Fabiani M, Low KA, Tan CH, Zimmerman B, Fletcher MA, Schneider-Garces N, et al. Taking the pulse of aging: mapping pulse pressure and elasticity in cerebral arteries with optical methods. Psychophysiology. 2014;51:1072–88. 10.1111/psyp.12288

11. Charlton PH, Allen J, Bailón R, Baker S, Behar JA, Chen F, et al. The 2023 wearable photoplethysmography roadmap. Physiol Meas. 2023;44:111001. 10.1088/1361-6579/acead2

12. Hellqvist H, Karlsson M, Hoffman J, Kahan T, Spaak J. Estimation of aortic stiffness by finger photoplethysmography using enhanced pulse wave analysis and machine learning. Front Cardiovasc Med [Internet]. Frontiers; 2024 [cited 2026 July 17];11. 10.3389/fcvm.2024.1350726

13. Kirilina E, Jelzow A, Heine A, Niessing M, Wabnitz H, Brühl R, et al. The physiological origin of task-evoked systemic artefacts in functional near infrared spectroscopy. NeuroImage. 2012;61:70–81. 10.1016/j.neuroimage.2012.02.074

14. Tachtsidis I, Scholkmann F. False positives and false negatives in functional near-infrared spectroscopy: issues, challenges, and the way forward. Neurophotonics [Internet]. 2016 [cited 2019 Sept 28];3. 10.1117/1.NPh.3.3.031405

15. Gagnon L, Cooper RJ, Yücel MA, Perdue KL, Greve DN, Boas DA. Short separation channel location impacts the performance of short channel regression in NIRS. NeuroImage. 2012;59:2518–28. 10.1016/j.neuroimage.2011.08.095

16. Tong Y, Hocke LM, Frederick B deB. Isolating the sources of widespread physiological fluctuations in functional near-infrared spectroscopy signals. J Biomed Opt. 2011;16:106005. 10.1117/1.3638128

17. Scholkmann F, Tachtsidis I, Wolf M, Wolf U. Systemic physiology augmented functional near-infrared spectroscopy: a powerful approach to study the embodied human brain. Neurophotonics. 2022;9:030801. 10.1117/1.NPh.9.3.030801

18. Arridge SR, Schweiger M. Direct calculation of the moments of the distribution of photon time of flight in tissue with a finite-element method. Appl Opt. 1995;34:2683–7.

19. Liebert A, Wabnitz H, Steinbrink J. Time-resolved multidistance near-infrared spectroscopy of the adult head: intracerebral and extracerebral absorption changes from moments of distribution of times of flight of photons. Appl Opt. 2004;43:3037–47.

20. Ban HY, Barrett GM, Borisevich A, Chaturvedi A, Dahle JL, Dehghani H, et al. Kernel Flow: a high channel count scalable time-domain functional near-infrared spectroscopy system. J Biomed Opt. SPIE; 2022;27:074710. 10.1117/1.JBO.27.7.074710

21. Dubois J, Field RM, Jawhar S. Reliability of brain metrics derived from a time-domain functional near-infrared spectroscopy system. Sci Rep. 2024;14:17500.

22. Kernel. Cognitive Aging. OpenNeuro; 2026. 10.18112/openneuro.ds009191.v1.0.1

23. Obrig H, Neufang M, Wenzel R, Kohl M, Steinbrink J, Einhäupl K, et al. Spontaneous low frequency oscillations of cerebral hemodynamics and metabolism in human adults. NeuroImage. 2000;12:623–39. 10.1006/nimg.2000.0657

24. Schroeter ML, Schmiedel O, von Cramon DY. Spontaneous Low-Frequency Oscillations Decline in the Aging Brain. J Cereb Blood Flow Metab. SAGE Publications Ltd STM; 2004;24:1183–91. 10.1097/01.WCB.0000135231.90164.40

25. Vermeij A, Meel-van den Abeelen ASS, Kessels RPC, van Beek AHEA, Claassen JAHR. Very-low-frequency oscillations of cerebral hemodynamics and blood pressure are affected by aging and cognitive load. NeuroImage. 2014;85 Pt 1:608–15. 10.1016/j.neuroimage.2013.04.107

26. Peeters B, De roeck G. REFERENCE-BASED STOCHASTIC SUBSPACE IDENTIFICATION FOR OUTPUT-ONLY MODAL ANALYSIS. Mech Syst Signal Process. 1999;13:855–78. 10.1006/mssp.1999.1249

27. Schmid PJ. Dynamic mode decomposition of numerical and experimental data. J Fluid Mech. Cambridge University Press; 2010;656:5–28. 10.1017/S0022112010001217

28. Tu JH, Rowley CW, Luchtenburg DM, Brunton SL, Kutz JN. On dynamic mode decomposition: Theory and applications. J Comput Dyn. American Institute of Mathematical Sciences; 2014;1:391. 10.3934/jcd.2014.1.391

29. Kutz JN, Brunton SL, Brunton BW, Proctor JL. Dynamic Mode Decomposition [Internet]. Society for Industrial and Applied Mathematics; 2016 [cited 2024 June 4]. 10.1137/1.9781611974508

30. Zhao F, Tomita M, Dutta A. Operational Modal Analysis of Near-Infrared Spectroscopy Measure of 2-Month Exercise Intervention Effects in Sedentary Older Adults with Diabetes and Cognitive Impairment. Brain Sci. 2023;13:1099. 10.3390/brainsci13071099

31. Stefanski M, Arora Y, Cheung M, Dutta A. Modal Analysis of Cerebrovascular Effects for Digital Health Integration of Neurostimulation Therapies—A Review of Technology Concepts. Brain Sci. Multidisciplinary Digital Publishing Institute; 2024;14:591. 10.3390/brainsci14060591

32. Dutta A. Output-only modal analysis of prefrontal fNIRS during cognitive task performance: a reproducible frequency shift. NeuroImage Rep. 2026;6:100438. 10.1016/j.ynirp.2026.100438

33. Chen L, Li S, Liu L, Huang G, Zhuang Y, Chen Z, et al. A Four-Wavelength Photoplethysmography dataset for non-invasive hemoglobin assessment. Sci Data. 2026;13:564. 10.1038/s41597-026-06945-6

34. Uhlenbeck GE, Ornstein LS. On the theory of the Brownian motion. Phys Rev. 1930;36:823–41. 10.1103/PhysRev.36.823

35. Singh R, Ghosh D, Adhikari R. Fast Bayesian inference of the multivariate Ornstein- Uhlenbeck process. Phys Rev E. 2018;98:012136. 10.1103/PhysRevE.98.012136

36. Epstein B. Some applications of the Mellin transform in statistics. Ann Math Stat. 1948;19:370–9. 10.1214/aoms/1177730201

37. Nadeau C, Bengio Y. Inference for the Generalization Error. Mach Learn. 2003;52:239–81. 10.1023/A:1024068626366

38. Kernel. Flow 2 Spec Sheet [Internet]. [cited 2026 Dec 26]. https://www.kernel.com/specs/Flow%202%20Spec%20Sheet.pdf. Accessed 26 Dec 2026

39. Dutta A. Depth-Resolved Vascular Aging Biomarkers: Modal Analysis [Internet]. ResearchGate; 2026 July. 10.13140/RG.2.2.25859.46881

40. Liu D, Dutta A, Nadig S. Temple PPG Morphology Demonstrates a Stronger Cardiovascular Age Signal Than Wrist Sites [Internet]. bioRxiv; 2026. 10.64898/2026.08.19.745616

